# Understanding Healthcare Data Quality Through a Socio–Technical Lens: Evidence from 18 Professionals

**DOI:** 10.64898/2026.12.21.26371091

**Authors:** Phuong Pham

**Author notes:** Corresponding Author: Phuong Pham, PhD.

## Abstract

**Objective:** To examine how healthcare professionals across intersecting roles understand, experience, and navigate data quality challenges within socio–technical systems.

**Materials and Methods:** A qualitative, exploratory multiple–case study was conducted using semi–structured interviews with 18 professionals across clinical, health information, and technical roles in the United States. Transcripts were analyzed thematically in NVivo using inductive and deductive coding grounded in Socio–Technical Systems (STS) theory, with thematic saturation reached at the 18th interview.

**Results:** Participants reported persistent data quality challenges—most visibly incomplete or missing records, alongside format and schema mismatches, real–time charting pressures, training and policy gaps, and system outages or capacity limits. Professional role shaped which issues were most observable: frontline staff emphasized point–of–care gaps and record–access disruptions, whereas health information and technical personnel highlighted cross–system integration, deduplication, and downstream modeling bottlenecks. While EHR validation prompts, profiling tools, dashboards, and cloud pipelines improved visibility and consistency, their effectiveness depended on workflow alignment and cross–role coordination.

**Discussion:** Healthcare data quality challenges persist not merely because they are socio–technical, but because technical, behavioral, and organizational drivers are deeply entangled in daily work. Consequently, purely technical controls cannot sustain data reliability when deployed into unaligned workflows or unsupported organizational environments.

**Conclusion:** Sustainable healthcare data quality requires coordinated socio–technical strategies that pair targeted, workflow–preserving validation and explicit quality measurement with role–specific training, realistic workload trade–offs, and shared cross–unit governance.

**Author Summary:** In my study, I explored why keeping patient health records accurate and reliable remains a daily challenge in healthcare, even when hospitals use modern computer tools and automated checks. I interviewed eighteen healthcare workers in the United States—including nurses, therapists, health counselors, health record specialists, data engineers, and analysts—to see how health information is created, shared, and used across different jobs. I found that data problems rarely come from a single computer bug or individual mistake alone. Instead, they grow out of everyday pressures and mismatched priorities across people and workplaces. For example, busy care staff focus on recording urgent care details quickly during patient visits, while data specialists need neatly organized information for long-term tracking, planning, and research. When computer systems, schedules, training, and team rules do not line up, small gaps early on can snowball into missing details or confusing records later. My findings suggest that better software alone cannot fix health data quality; lasting improvement requires supportive schedules, clear teamwork, practical training, and shared rules that help both care teams and data specialists.

## Introduction

Electronic Health Records (EHRs) serve as the primary digital infrastructure for healthcare delivery by centralizing longitudinal patient histories, structuring clinical documentation, and enabling real–time information exchange across multidisciplinary care teams [1, 2]. Beyond point–of–care charting, EHR systems coordinate diagnostic orders and medication administration, support clinical decision–support alerts, inform hospital resource allocation and billing, facilitate regulatory quality reporting, and supply the longitudinal datasets required for clinical research and predictive analytics [1, 3, 4]. However, the operational and clinical value of these functions depends entirely on the integrity of the underlying records. Across healthcare organizations, persistent data quality defects—including incomplete clinical histories, conflicting entries across departmental modules, delayed documentation, and unstandardized free–text notes—routinely disrupt care delivery and institutional performance [2, 3, 5]. In practice, omitted allergy or medication records can trigger adverse drug events and duplicate diagnostic testing; inconsistent diagnostic coding distorts hospital capacity planning and reimbursement; and unrecorded shifts in clinical workflows introduce systematic bias into secondary research and predictive risk models [3, 4, 6].

Despite widespread recognition of these risks, healthcare data quality remains difficult to define, measure, and govern because “data quality” itself is neither a static property nor a settled concept. Within broader information systems and data engineering scholarship, researchers continue to debate how data quality should be conceptualized—ranging from intrinsic conformance to technical specifications to contextual “fitness for use” across shifting operational tasks [6–8]. These debates extend to which quality dimensions—such as completeness, accuracy, consistency, plausibility, timeliness, and provenance—take priority, as well as how automated profiling rules versus domain–specific validation frameworks should measure them [1, 6, 7, 9, 10]. In clinical environments, these conceptual tensions are amplified by the dual role of EHRs: records entered rapidly under intense clinical time pressure for immediate patient care are subsequently extracted and repurposed for population health, quality auditing, and machine learning [3, 4, 11, 12]. Consequently, data deemed adequate for bedside handoffs may fail completeness or standardization thresholds required for cross–institutional interoperability or algorithmic modeling [4, 11–13].

Existing efforts to resolve these challenges have relied heavily on computational, statistical, and machine learning methods designed to automate anomaly detection, impute missing fields, and enforce structural validation rules [1, 4, 9, 10]. Yet technical validation alone cannot prevent defects rooted in frontline documentation burden, misaligned clinical workflows, training gaps, or ambiguous organizational policies [2, 5, 14, 15]. To examine why technical interventions frequently fall short in complex clinical settings, health informatics scholars have increasingly adopted Socio–Technical Systems (STS) theory—an organizational framework positing that system outcomes emerge from the ongoing interaction among technological infrastructure (software, interfaces, and data architectures), human factors (clinicians, staff, and analysts), and organizational structures (policies, workflows, and governance) [14, 16–18]. From an STS perspective, EHR data quality is not merely an attribute of database architecture or individual clinician compliance, but an emergent outcome of how well technical tools align with daily clinical routines and organizational policies [14, 16, 17].

Beyond technical validation and frontline documentation workflows, scholarship on data governance and maturity models emphasizes that sustainable data quality requires formalized decision rights, clear accountability, standardized metadata, and progressive institutional capability across the data lifecycle [7, 8, 12, 18]. Healthcare data quality frameworks—including maturity assessments and domain–specific evaluation models such as the METRIC framework for trustworthy medical machine learning [12]—typically conceptualize quality improvement as an organizational progression from ad–hoc, reactive troubleshooting toward standardized governance, provenance tracking, and continuous monitoring. Recent empirical work on European health data stakeholders further demonstrates that practical hands–on experience with health data does not automatically translate into organizational readiness, revealing persistent gaps in quality metric application, metadata management, role clarity, and dedicated governance structures [18]. However, governance and maturity models largely specify target organizational states or macro–level competency deficits without illuminating the day–to–day socio–technical friction through which frontline clinicians, health information managers, and technical practitioners experience—and inadvertently create—data quality breakdowns for one another in routine practice.

While prior studies have examined EHR usability, clinician documentation burden, organizational governance, and automated validation methods, these dimensions are largely investigated separately within single–stakeholder cohorts [1, 2, 5, 6]. Yet sustaining reliable data across the clinical data life cycle requires ongoing coordination among clinical, technical, and administrative personnel whose intersecting workflows and lived perspectives remain seldom examined together [6, 15, 17]. To address this gap, this study employs a qualitative, exploratory multiple–case design grounded in STS theory [15, 17] to investigate how 18 healthcare professionals across clinical, technical, and administrative roles in the United States understand and experience data quality challenges in daily practice. By integrating cross–role accounts within a unified socio–technical framework, this study clarifies how technological constraints, human practices, and organizational structures interact to shape EHR data integrity—addressing the central research question: *How do professionals across clinical, health information, and technical roles understand, experience, and navigate data quality challenges across the clinical data life cycle?*

## Literature Review

### Computational and Machine Learning Approaches to EHR Data Quality

Research on automated EHR data quality assessment has focused primarily on detecting structural, completeness, and plausibility defects after records are entered into clinical databases [1, 3, 9, 10]. Reviewing automated EHR profiling tools, Ozonze et al. [1] showed that rule–based scripts and statistical outlier checks effectively flag missing fields, out–of–range values, and temporal impossibilities, yet remain concentrated on intrinsic database dimensions while missing semantic inaccuracies where entries are syntactically valid but clinically wrong.

To move beyond static rules, machine learning models—including clustering, decision trees, and neural networks—have been deployed within clinical data warehouses and extract–transform–load (ETL) pipelines to detect anomalies and impute missing laboratory or demographic values across large repositories [9, 10]. While these post–hoc batch implementations scale screening across millions of records, they remain insufficient as standalone solutions: statistical models infer correctness from historical frequency rather than clinical truth, cannot resolve ambiguity in unstructured notes, and neither prevent point–of–care entry error nor reconcile divergent departmental conventions [1, 9, 10].

### Downstream Consequences for Analytics and Clinical Decision–Making

Unresolved upstream defects propagate through the clinical data life cycle and distort secondary analytics, predictive modeling, and clinical research [3, 4, 6, 11–13, 19]. Mapping data capture and integration across life–cycle stages, An et al. [11] demonstrated that unstandardized terminology and fragmented EHR modules degrade reliability prior to analytical reuse.

Empirically, van Maurik et al. [4] showed that clinical prediction models built from routine secondary–care EHRs suffer degraded calibration when departments switch laboratory analyzers, alter clinical protocols, or apply inconsistent free–text conventions—organizational shifts invisible to algorithmic validation. Similarly, Lim et al. [3] demonstrated that generic table–level completeness scores mask variable–level missingness in longitudinal research cohorts, introducing selection bias, while Schwabe et al. [12] and Gregório et al. [13] highlighted how unexamined data quality and representativeness gaps compromise medical AI trustworthiness and clinical trial generalizability.

### Human Workflow and Organizational Determinants

Parallel research demonstrates that documentation quality is shaped by frontline human factors and institutional governance [2, 5, 14, 20]. In a scoping review of 111 studies, Moy et al. [5] linked high charting volume, rigid templates, and time–pressured workflows to clinician cognitive overload, copy–paste behaviors, and incomplete documentation. At the organizational level, Makeleni and Cilliers [2] identified clear governance policies, ongoing staff training, and standardized procedures as critical determinants of electronic medical record quality in public hospitals, while Lighterness et al. [20] showed across quality–improvement reviews that post–hoc technical cleaning fails without root–cause workflow redesign, training, and clinician–analyst feedback loops.

### Socio–Technical Systems (STS) Framework in Healthcare Data Quality

Originated by Trist and Bamforth [15] and adapted to health IT by Sittig and Singh [17] and Harrison et al. [14], Socio–Technical Systems (STS) theory posits that system performance depends on jointly optimizing three interdependent subsystems:

• Technological Subsystem: Hardware, EHR interfaces, structured templates, validation rules, database schemas, interoperability standards, and analytical pipelines [1, 17].

• Human Subsystem: Frontline clinicians, therapists, nurses, health information managers, and data engineers/analysts, including their cognitive workload, documentation habits, and technical literacy [5, 12, 17].

• Organizational Subsystem: Institutional governance, documentation policies, training programs, departmental boundaries, and regulatory reporting mandates [2, 16, 17].

In clinical settings, friction across these subsystems directly generates data quality defects [14, 17]. For example, when rigid EHR interfaces (technological) collide with time–pressured charting (human), clinicians often bypass structured fields for free–text shortcuts, leaving structured allergy or problem tables incomplete for downstream analytics [3, 4, 5, 14]. Similarly, when a unit updates clinical protocols or lab equipment (organizational) without updating EHR schemas or alerting data teams (technological/human), incoming records shift silently and distort predictive models [4, 6]. Conversely, pairing EHR validation prompts with clear cross–unit policies, role training, and clinician–analyst feedback loops aligns capture with downstream use [2, 16, 20].

### Synthesis and Research Gap

While automated profiling studies analyze retrospective databases without examining frontline workflows [1, 3, 4] and documentation–burden or governance studies focus primarily on clinicians or single institutional groups [2, 5], sustaining EHR data quality requires daily coordination across clinical, health information, and technical staff [6, 14, 17]. Examining how professionals across these intersecting roles jointly experience socio–technical friction addresses a documented empirical need in health informatics.

## Methods

### Study Design

This study employed a qualitative, exploratory multiple–case design informed by Socio–Technical Systems (STS) theory [14–17, 21] to examine how professionals across clinical, health information, and technical roles experience and navigate healthcare data quality challenges in daily work. Because participants were recruited across varied U.S. healthcare organizations to capture cross–role perspectives across diverse clinical and operational settings, an exploratory multiple–case interview approach provided a direct fit for examining shared and role–differentiated patterns across the clinical data life cycle [22–24].

### Working Definition of Data Quality and Shared Understanding

No single rigid, prescriptive definition of “data quality” was imposed on participants prior to or during the interviews. Instead, participants were recruited based on their everyday operational involvement with healthcare data and invited to describe data quality challenges, tools, and practices from their own professional vantage points. During instrument field–testing with two volunteers prior to the main study, minor clarifications were introduced to define operational terms such as data quality enhancement process and data quality tool integration so interview prompts remained clear across roles. However, because participants entered the study from varied clinical, technical, and health information backgrounds—and because data quality encompasses multiple dimensions (such as accuracy, completeness, consistency, timeliness, and fitness for use)—their accounts reflected role–situated interpretations rather than a single pre–agreed definition. This variation in how participants conceptualized and prioritized data quality is explicitly noted as a study limitation in the Discussion.

### Participants, Participating Organizations, and Recruitment

Participants were recruited between 01 September 2024 and 30 June 2025 through LinkedIn (targeting U.S. healthcare informatics, clinical data, and health information management groups alongside direct professional outreach) using purposive and criterion–based sampling to identify practitioners with direct daily involvement in healthcare data workflows [25, 26]. Prospective participants reviewed an electronic study overview, completed an electronic written informed consent form, and filled out a structured screening and demographic questionnaire via Google Forms. Eligibility required meeting three inclusion criteria: (1) being at least 18 years old, (2) being employed in a healthcare organization, and (3) working directly with healthcare data on a daily basis.

From approximately 50 initially identified leads, 25 individuals consented and completed screening, and 18 met all eligibility criteria and completed interviews (P1–P18). To protect participant and institutional confidentiality under IRB requirements, specific employer names were de–identified; however, participants worked across diverse U.S. healthcare settings, including hospital systems, outpatient and rehabilitation clinics, behavioral health services, health information management departments, and healthcare analytics/technology organizations. A deliberate cross–role composition spanning clinical/care–adjacent roles (P5, P15, P16), health information/administrative management (P11), and data/technical engineering, science, and analytics roles (P1–P4, P6–P10, P12–P14, P17, P18) was sought because Socio–Technical Systems (STS) theory treats data quality as an emergent property of cross–functional interactions rather than a single profession [14–17, 21] (see Table 1).

**Table 1.**
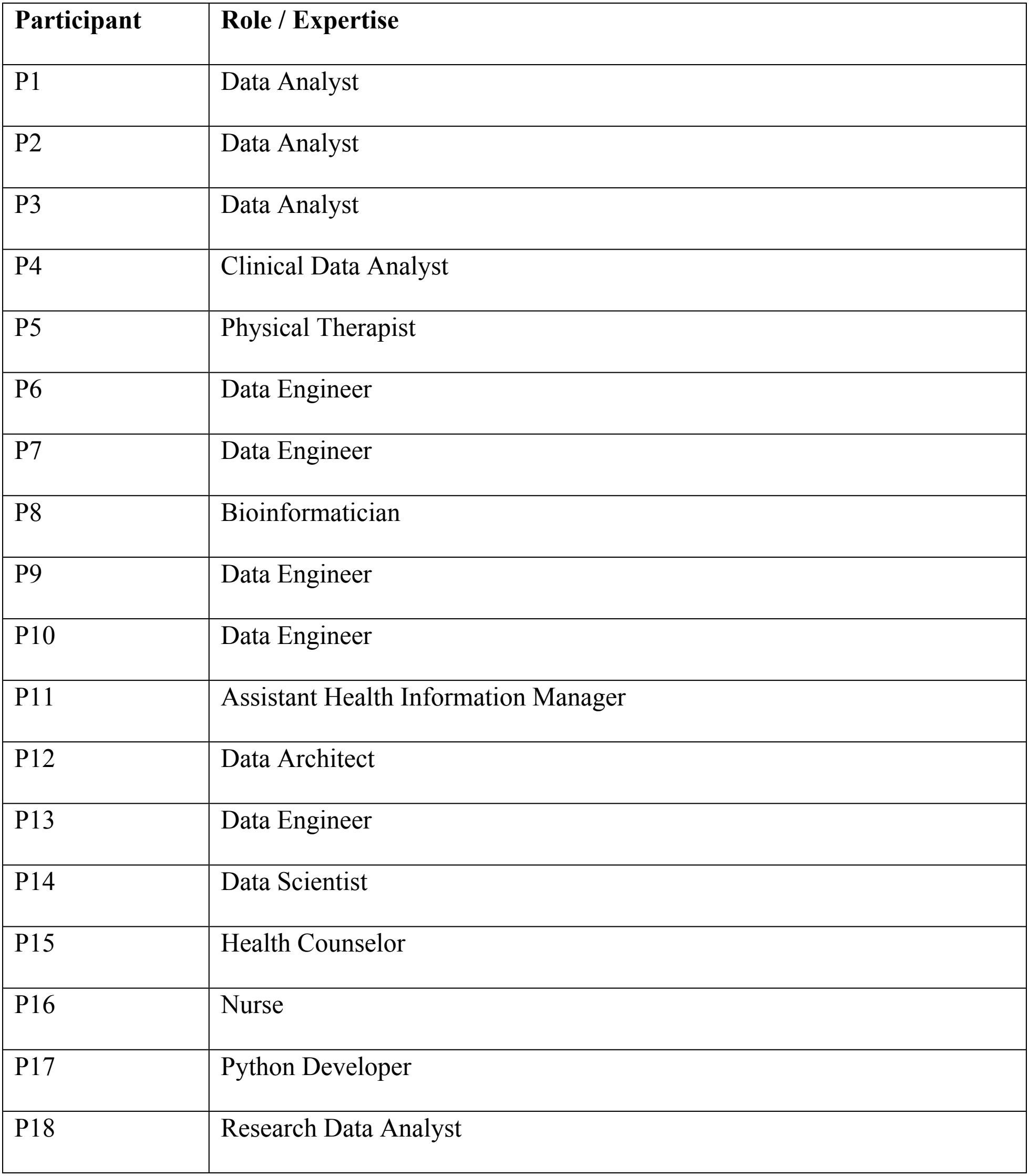
Participant roles and expertise.

### Data Collection and Interview Structure

Data collection was conducted through semi–structured, one–on–one interviews via Microsoft Teams lasting approximately 45 to 60 minutes (with two field–test sessions running 25–45 minutes) [27, 28]. To avoid imposing STS categories onto participants prematurely, interviews began with open–ended, non–directive questions asking participants to describe their daily data workflows, the most common data quality issues they encountered, concrete examples of how those issues affected their work, and the tools or practices used to manage them. Follow–up probes explored organizational routines, cross–team communication, training, and system constraints only after participants introduced operational context. All interviews were audio–recorded with consent, transcribed, verified against recordings, and paired with field notes and available governance/training artifacts for contextual triangulation [27].

### Researcher Positionality and Reflexivity

Reflexivity was maintained throughout data collection and analysis to examine how the researcher’s background in information technology and data systems shaped inquiry and interpretation [29, 30]. Because a technical background can predispose an analyst to view data defects primarily through schemas, pipelines, or validation rules, the researcher recorded analytical memos after interviews to question technical assumptions and attend closely to clinical workflow pressures and organizational constraints raised by participants [29, 30]. During coding and theme refinement, initial expectations that technical validation and profiling tools would be treated as primary remedies were challenged by participants’ emphasis on workflow trade–offs, uneven role visibility, and departmental inertia—leading to a focus on how technical tools interact with human routines and organizational structures rather than operating as standalone fixes.

### Data Analysis, Coding Structure, and Data Saturation

Interview transcripts were cleaned, de–identified, verified against audio recordings, and analyzed in NVivo using Braun and Clarke’s six–phase thematic analysis workflow grouped into three operational stages (Table 2) [23, 24, 31, 32]. Coding combined inductive, line–by–line open coding of participant accounts with deductive mapping onto the three STS subsystems (technological, human, and organizational) using constant comparative analysis and reflexive memos [29, 30, 33–35]. Specifically, initial inductive codes (e.g., *missing patient history*, *real–time charting pressure*, *unclear unit policies*, *schema/format mismatch*, *EHR downtime*, *validation prompts*) were clustered into axial categories reflecting operational mechanisms, which were then synthesized into four overarching analytical themes: (1) *Inconsistent and Incomplete Data: Upstream Gaps and Downstream Fragility*, (2) *Human Error and Workflow Gaps: Everyday Pressures on Documentation*, (3) *Technology Limitations and Infrastructure Constraints: Structural Bottlenecks*, and (4) *Technology as a Partial Enabler: Value Contingent on Alignment*.

**Table 2.** Phases of qualitative data analysis.

| **Phase** | **Steps Included** | **Description** |
|---|---|---|
| Phase 1: Data Preparation | Data immersion | Interview transcripts were recorded, transcribed, cleaned, anonymized, and reviewed multiple times to ensure accuracy and familiarity with participant experiences. |
| Phase 2: Coding & Theme Development | Initial coding, theme search, theme review, theme definition | Transcripts were uploaded into NVivo and coded line–by–line. Codes were refined through iterative cycles and grouped into broader categories. Themes were developed, reviewed, and aligned with the Socio–Technical Systems (STS) framework. |
| Phase 3: Presenting Findings | Theme naming, report generation | Final themes were defined, named, and supported with verbatim participant quotes. Themes were compared with organizational documents for triangulation, and findings were organized for reporting. |

Data saturation was tracked systematically during concurrent data collection and coding by logging new inductive codes generated per interview batch [25, 36, 37]. Early interviews (P1–P5) yielded the foundational codebook (24 distinct codes across technical, workflow, and policy dimensions). Subsequent batches produced progressively fewer novel concepts: P6–P9 added six codes (primarily around pipeline capacity, cloud integration, and real–time validation), P10–P15 added two codes (pertaining to cross–hospital schema divergence and EHR outage access), and P16–P17 added two codes (real–time bedside charting constraints and multi–tool API synthesis). Interview P18 reinforced existing categories without generating any new codes, confirming that thematic saturation had been reached.

### Trustworthiness and Rigor

Methodological rigor was established through cross–role and multi–source triangulation (credibility) [23, 31, 32, 34, 35], transparent documentation of analytic procedures and protocol updates (dependability) [31, 32], reflexive memos and audit trails (confirmability) [27, 32, 37, 38], and detailed role/context descriptions (transferability) [32], alongside peer debriefing and consensus checks [39, 40].

### Ethical Considerations

The study followed established ethical standards for qualitative research, including informed consent, de–identification, participant confidentiality, and secure data storage [41]. Formal Institutional Review Board (IRB) approval from the University of the Cumberlands was obtained prior to data collection.

## Findings

Qualitative analysis across 18 healthcare professionals (P1–P18) indicates that data quality challenges rarely stem from a single isolated cause. Instead, they reflect recurring interactions among technical systems, human practices, and organizational structures across the clinical data life cycle. Because participants occupy different positions—spanning clinical/care–adjacent roles, health information and administrative functions, and technical/data roles—their accounts highlight both shared system friction and role–specific visibility into data quality. Notably, missing or incomplete records are often the most immediately observable gaps in everyday work, whereas accuracy flaws, semantic/schema mismatches and representational errors can remain hidden until downstream reconciliation, cross–system integration, or analytical validation occurs.

### Inconsistent and Incomplete Data: Upstream Gaps and Downstream Fragility

Participants across clinical, health information, and data roles identified missing values, format mismatches, and conflicting records as pervasive obstacles affecting daily care coordination, cross–system integration, and downstream analytics (P1–P4, P8–P13, P18). Rather than occurring in isolation, incomplete or inconsistent data often reflected divergent definitions, collection/storage gaps, unclear departmental policies, and cross–unit format differences.

Role context shaped which aspects of incompleteness and inconsistency stood out most. Clinical and care–adjacent perspectives highlighted how early capture and incomplete or conflicting records disrupt immediate patient care and decision–making (P2, P4, P5, P8, P15, P16), whereas health information, engineering, and analytical roles emphasized how missing fields, format differences, and fragmented records complicate reconciliation, deduplication, and downstream modeling (P1, P9–P14, P17, P18). Because missingness is immediately apparent when records are reviewed or queried, participants frequently reported it first, even as underlying accuracy, terminology, or schema discrepancies quietly undermined downstream reliability. For example, P4 pointed to breakdowns in how data is collected and stored leaving records incomplete, and P2 explained how missing patient data creates downstream challenges: *“Having less information or data about a patient could result in challenges… You will not be able to get the facts about what you have been given to the patient in terms of drugs, injections, or any other treatments.”* Alongside missingness, participants also surfaced less immediately visible inconsistencies—such as conflicting entries across providers, unstandardized clinical terms, or fragmented schemas— that only became obvious during cross–check analysis. Together, these accounts show how localized capture, policy, or schema gaps propagate into broader integration and interpretation challenges.

Crucially, participants’ accounts also revealed that “completeness” and “fitness for purpose” carried distinct operational meanings across roles, creating cascading effects along the data life cycle. For frontline clinicians and care–adjacent staff (P5, P15, P16), a record was functionally adequate if it captured immediate clinical observations and treatment actions needed for safe point–of–care decisions and shift handoffs. By contrast, for health information managers (P11), data engineers (P6, P7, P9, P10, P13), and data analysts or scientists (P1–P4, P14, P18), fitness for purpose required structured, standardized, longitudinal variables across encounters and facilities. Consequently, when clinical staff omitted non–immediate fields or recorded nuances in narrative notes under time pressure, those upstream adaptations translated downstream into missing structured variables, duplicate records, and schema mismatches that impeded cross–system integration and predictive modeling.

### Human Error and Workflow Gaps: Everyday Pressures on Documentation

Human and workflow factors—including training gaps, real–time charting demands, inconsistent routines, and competing operational policies—shaped how reliably information was entered and moved across teams (P1, P3, P5, P9, P11, P15–P17). Rather than treating entry errors purely as individual carelessness, participants pointed to day–to–day workflow conditions that make consistent documentation harder to sustain—and make surface–level omissions or formatting mistakes more likely when staff are pressed for time.

How these pressures manifested varied across the roles. Frontline and care–adjacent workflows often involve balancing immediate care or note–taking with timely documentation—as P16 underscored regarding real–time charting: *“I’m always writing down real–time data… It’s always important to write down notes in real time.”* Meanwhile, participants involved in data handling, governance, and integration pointed to training gaps and cross–team workflow differences that create errors or friction when data moves between tools. P1 linked gaps in preparation and tools to data–handling mistakes: *“People have insufficient training and data quality tools. They don’t have the understanding of the protocols, and it leads to misunderstanding and errors in data handling.”*

In effect, documentation shortcuts or delayed entries made to preserve real–time patient flow at the point of care (P16) became downstream data–cleaning and reconciliation burdens for analysts and developers (P1, P17) who lacked direct visibility into the clinical context in which those records were created.

### Technology Limitations and Infrastructure Constraints: Structural Bottlenecks

Participants also described structural technical constraints—including system capacity/overload limits, EHR outages, schema mismatches across organizations, and resistance to changing established routines—that restrict data availability and reliability (P3, P6, P12, P14, P15). When infrastructure falters or schemas diverge across systems, technical limits compound everyday human and workflow pressures—sometimes making records abruptly unavailable (P15) and other times masking subtle structural mismatches across platforms (P14).

Different roles experienced these bottlenecks at distinct points in the data life cycle. When a core system goes down, clinical and operational users face immediate access barriers, as P15 noted: *“There are times when the EHR system experiences outages or failures, rendering patient records inaccessible.”* By contrast, cross–organizational data exchange and data management roles more often confront structural schema and capacity constraints across systems: P14 pointed out, *“Different hospitals… have different formats… the schema structure of each of them is not consistent,”* while P6 noted capacity limits: *“Maybe there’s too much data, so it can’t fit in the system,”* and P17 described the effort required to prevent friction when moving data across tools: *“We also try to make sure that these tools integrate well with each other so that we don’t have any problem like transferring or synthesizing data from one tool to another.”* These technical constraints are further compounded by organizational inertia, as P3 observed regarding resistance to changing established routines: *“The hospitals and organizations might not want to change their ways of doing things before because they don’t want to buy the idea.”*

### Technology as a Partial Enabler: Value Contingent on Alignment

At the same time, participants reported that digital tools—including built–in EHR validation and prompts, cloud integration, data profiling/standardization tools, and analytical dashboards—can strengthen data visibility, anomaly detection, and consistency (P3, P7–P13, P15, P17, P18).

Depending on their role, participants saw value in different mechanisms: real–time validation and structured prompts help catch issues closer to entry (P9), whereas cloud integration, profiling, standardization, and dashboards help technical and analytical staff detect missing values, duplicates, or anomalies across datasets (P7, P8, P10, P12, P13, P18).

Crucially, however, participants’ accounts indicate that technical controls deliver durable value only when supported by clear standards, aligned workflows, and cross–role coordination rather than operating in isolation.

## Synthesis

Healthcare professionals recognize data quality issues as inherently socio–technical, arising from dynamic interactions among technical tools, human actors, and organizational structures.

Because no single role observes every stage of the clinical data life cycle, what practitioners notice first—such as missing or incomplete fields—reflect both their immediate operational vantage point and broader upstream capture, workflow, governance, and interoperability conditions. Technical shortcomings frequently exacerbate human and organizational vulnerabilities, while human factors and organizational policies often exacerbate technological limitations. Although technological interventions—such as automated validation and real–time dashboards—can enhance accuracy and workflow efficiency, their ultimate efficacy depends on adequate training, interprofessional collaboration, and sustained organizational commitment.

Ultimately, data quality problems are not rooted in any single domain; rather, they reflect the compounding, reciprocal influences among technical systems, human behavior, and organizational subsystems. Thus, maintaining data integrity is an institutional challenge that extends beyond technological upgrades to require coordinated strategies across socio–technical dimensions.

## Discussion

### Alignment with Socio–Technical and Healthcare Data Quality Literature

Rather than functioning as an isolated technical attribute, healthcare data quality in this study emerged from ongoing friction across technological infrastructure, human routines, and organizational structures—aligning with foundational and health–specific socio–technical frameworks [14–17, 21] and contemporary data quality reviews [6–8, 19]. Where prior studies often examine clinician documentation burden [5], automated data profiling [1, 3], or institutional governance [2] in separate silos, the present findings show how those pressures intersect across roles in everyday operations. Specifically, participants’ accounts of incomplete and conflicting records echo life–cycle and secondary–use research showing that upstream capture gaps, unstandardized definitions, and fragmented schemas propagate downstream into reconciliation challenges, clinical risk, and analytical distortion [3, 4, 6, 11–13, 19]. Likewise, reports of charting pressure, inconsistent routines, and ambiguous departmental guidance reinforce evidence that documentation quality depends heavily on workload conditions, staff training, and governance clarity rather than individual carelessness alone [2, 5, 20].

### Role–Situated “Fitness for Purpose” and Cross–Role Cascading Effects

Engaging with broader information systems and health data quality scholarship [6–8, 11, 18, 19], these findings demonstrate that healthcare data quality challenges are driven not simply by isolated errors, but by competing definitions of “fitness for purpose” across professional roles.

Consistent with conceptual frameworks framing data quality as task–dependent [6–8], clinicians, health information managers, and data practitioners in this study evaluated record adequacy through fundamentally different operational lenses. For frontline providers, documentation serves immediate care coordination under severe time constraints [5]; capturing essential clinical actions in real time takes priority over exhaustive structured coding. For data engineers, architects, and data scientists, however, secondary reuse requires syntactic consistency, longitudinal completeness, and standardized schemas across systems [3, 4, 11, 12]. Because these roles operate at opposite ends of the clinical data life cycle without shared feedback loops, upstream workflow adaptations—such as relying on free–text notes or skipping secondary fields during busy shifts—cascade downstream into missing values, entity–resolution failures, and biased analytical datasets [3, 4, 11, 12, 19].

### Why Socio–Technical Challenges Persist Inside Healthcare Organizations

Beyond documenting what practitioners experience, these accounts help explain why data quality problems remain deeply entrenched even in digitized healthcare organizations. First, healthcare workflows exhibit asymmetric cost–benefit incentives: frontline clinicians bear the immediate cognitive and time cost of structured data entry during patient encounters, whereas the benefits of standardized, complete records accrue largely downstream to administrative reporting, interoperability, and analytics teams [5, 14]. Without mechanisms that return direct clinical value at the point of care, documentation standards are easily experienced as bureaucratic friction rather than clinical support. Second, organizational autonomy and siloed governance sustain local variations in templates, clinical definitions, and departmental policies [2, 17]. When units optimize workflows independently or resist procedural change, schema and terminology divergence become institutionalized across departments and partner hospitals. Third, observability asymmetry skews organizational attention: missing fields and system outages disrupt immediate tasks and are therefore readily reported, whereas semantic inaccuracies, silent protocol shifts, and representational distortions remain invisible until late–stage reconciliation or model validation [1, 3, 4, 6].

### Challenging Purely Technical Assumptions

These dynamics challenge a core assumption underlying purely computational or algorithmic approaches to healthcare data quality—namely, that post–hoc validation rules, automated profiling, and machine learning imputation can reliably remediate upstream data defects [1, 9, 10]. While automated tools effectively detect syntactic violations, missing fields, and statistical outliers inside databases, they infer correctness from structural rules or historical distributions rather than clinical context [1, 9, 10]. When incomplete or inconsistent records originate from real–time charting trade–offs, ambiguous unit policies, or cross–hospital schema mismatches, post–hoc technical cleaning treats symptoms without altering the organizational and behavioral conditions that continuously regenerate those defects [2, 5, 15]. Participants’ accounts suggest that technical controls—such as validation prompts, profiling scripts, and dashboards—often act as partial enablers whose practical value appears closely tied to role–tailored training, clear ownership, and cross–disciplinary coordination [2, 16, 18, 20].

### Novel Contribution to Healthcare Data Quality Research

The primary contribution of this study lies not in reiterating that healthcare data quality is socio–technical—a premise well established in health informatics [14–17, 21]—nor in cataloging macro–level competency deficits alone [17], but in exposing the lived cross–role mechanics through which socio–technical friction operates in daily practice. By integrating perspectives across clinical, health information, and technical functions (P1–P18), this study demonstrates how divergent role definitions of quality, uneven observability across quality dimensions, and upstream–to–downstream workflow cascades interact to make healthcare data quality uniquely resistant to single–domain fixes.

### Limitations

Several methodological limitations should be considered when interpreting these findings. First, the study relied on qualitative interviews with a purposively selected sample of 18 U.S. healthcare professionals across varied organizations, which supports analytic depth across roles but limits statistical generalizability and transferability to health systems with different regulatory, reimbursement, or digital maturity structures. Second, interview accounts capture self–reported perceptions and retrospective recollections, which naturally foreground immediately observable disruptions—such as missing records or system downtime—over undetected semantic, accuracy, or representational errors. Third, because no rigid single definition of data quality was imposed prior to interviewing, participants articulated role–situated priorities rather than evaluating a uniform set of formal quality metrics; while analytically illuminating, this variation reflects subjective professional perspectives rather than audited database measurements. Fourth, because the sample included predominantly technical, data, and health information professionals alongside three clinical/care–adjacent practitioners—and did not directly measure patient–level clinical outcomes or error rates—observations regarding frontline care workflows reflect participant accounts rather than direct clinical observation or patient safety audits.

## Implications

Healthcare professionals’ experience reveals that data quality challenges are fundamentally socio–technical, arising from the continuous interplay among technology, human behavior, and organizational structures. Translating these findings into practice requires concrete mechanisms as well as candid attention to operational trade–offs—particularly the risk that added training, documentation prompts, or validation checks increase cognitive and time burden for frontline staff whose primary goal is patient care and workflow continuity.

### Implications for Healthcare Practice

Widespread issues with inconsistent, incomplete, and fragmented data underscore the need for healthcare organizations to treat data quality as a shared clinical and operational priority rather than an isolated administrative task. However, because frontline clinicians already face high charting demands and time pressure, interventions should minimize added bedside friction rather than shifting quality policing onto clinicians. To balance reliability with workflow preservation, organizations must:

• Deploy targeted, non–disruptive validation at capture: Use lightweight, context–aware EHR checks—such as format/range checks, mandatory–field prompts restricted to essential care or reporting elements, and automated pre–population or defaults where safe—rather than intrusive alerts that trigger alert fatigue or workarounds.

• Pair point–of–care capture with downstream steward/analyst reconciliation: Route complex cross–record deduplication, terminology mapping, and retrospective auditing to health information, data engineering, or quality teams rather than asking clinicians to resolve multi–system discrepancies mid–visit.

• Establish structured cross–role feedback loops: Create practical communication channels between clinical, health information, and data/analytics staff so workflow bottlenecks and schema ambiguities are surfaced and resolved collaboratively without burdening daily shift handoffs.

### Implications for Technology and System Design

Participants’ accounts of interoperability friction, system outages, capacity limits, and fragmented schemas highlight the need to align technical controls with real–world clinical workflows and measurable data quality criteria. Rather than treating validation or dashboards as generic add–ons, system designers and health IT teams should specify which quality dimensions are targeted, how performance is tracked across the data life cycle, and how continuity is preserved when systems fail:

• Ensure infrastructure resilience and structured downtime continuity: Invest in high–availability architecture, proactive load/capacity management, and failover redundancy to prevent EHR outages and system overload, while maintaining standardized downtime capture forms and post–outage reconciliation workflows so records entered during disruptions are accurately reintegrated without duplication or data loss.

• Specify validation types across the pipeline: Combine input–level structural and range checks (at entry) with schema/terminology conformance checks (at ingestion/ETL) and cross–record consistency or plausibility rules (in analytics/warehousing).

• Monitor explicit quality dimensions and metrics: Ground monitoring dashboards in established healthcare data quality dimensions—such as completeness (field– and variable–level missingness rather than coarse table averages alone), accuracy and plausibility (clinical/domain validity and out–of–range or temporally impossible values), consistency and conformance (adherence to shared schemas, value sets, and cross–system formats), and timeliness (latency between event occurrence, documentation, and availability).

• Support interoperability and upstream anomaly detection: Standardize exchange schemas and data dictionaries across units and partner facilities, and pair automated profiling/anomaly alerts with clear triage thresholds so teams act on high–impact defects rather than low–value noise.

These requirements indicate that health information technology must be designed around operational realities—ensuring both reliable uptime and workflow–compatible quality checks— because even well–intentioned tools introduce errors or workarounds when poorly aligned with clinical practice.

### Implications for Organizational Policy and Governance

Addressing ambiguous accountability, resource constraints, and institutional inertia requires governance structures that account for real–world capacity limits. Policies that mandate higher data standards without commensurate time, staffing, or technical support risk encouraging superficial compliance or unrecorded workarounds. Healthcare leadership should:

• Clarify cross–departmental ownership and trade–offs: Define clear responsibilities across clinical, health information, and IT units for data definitions, schema updates, and issue escalation, explicitly weighing documentation burden against downstream clinical and analytical needs.

• Align staffing, capacity, and infrastructure investment: Allocate dedicated time, staffing, and system capacity for data governance, integration maintenance, and downtime resilience so quality expectations match operational bandwidth.

• Foster a non–punitive, learning–oriented culture: Encourage early reporting of data discrepancies, workflow mismatches, and tool limitations so teams can fix root causes rather than concealing errors.

### Implications for Training and Workforce Development

Because documentation gaps often reflect unclear protocols, tool unfamiliarity, and competing demands rather than simple carelessness, training programs must respect staff time constraints and focus on practical utility. Long, generic training sessions can pull clinicians away from care without improving day–to–day data reliability. Leadership should:

• Keep training concise, role–specific, and embedded in real tasks: Tailor brief, targeted modules to distinct roles (e.g., bedside charting workflows for clinicians vs. schema/ETL and quality profiling for data and health information staff), using realistic scenarios rather than abstract policy decks.

• Provide just–in–time and refresher support around changes: Deliver concise micro–guides or workflow walkthroughs when EHR templates, coding rules, or validation checks change, reducing initial confusion and rework.

• Create shared cross–role problem–solving forums: Host periodic, focused reviews where clinical, health information, and technical staff jointly examine recurring data defects and refine shared conventions.

### Implications for Future Research

To advance evidence–based socio–technical data quality management, future studies should move beyond descriptive accounts to test interventions and measurement approaches in practice:

• Evaluate workflow–preserving and socio–technical interventions: Measure how targeted workflow adjustments, role–specific training, and cross–functional governance affect both data quality metrics and clinician workload/alert burden.

• Assess validation, profiling, and AI/NLP tools in operational settings: Examine how rule–based validation, automated profiling, dashboards, and NLP/ML methods perform on semantic accuracy, context validity, and downstream model reliability without introducing new workflow friction.

• Compare across care settings and quality frameworks: Investigate how data quality priorities, observability gaps, and governance trade–offs vary across hospitals, outpatient clinics, specialties, and health systems using standardized data quality dimension frameworks.

### Overall Implication

Sustaining high–quality healthcare data requires deliberate socio–technical trade–off management—pairing targeted technical controls and clear data quality measurement with realistic workloads, role–aligned training, and cross–unit governance. When organizations align system design, quality metrics, and human capacity rather than simply adding more rules or tasks onto stretched teams, they can strengthen data reliability while supporting safe, efficient clinical care.

## Conclusion

Improving healthcare data quality in a reliable, sustainable way has remained an enduring challenge because technical, behavioral, and organizational forces are deeply entangled across different roles in everyday clinical practice. While existing governance frameworks and stakeholder surveys have established that data quality extends beyond technical infrastructure [2, 12, 18], this study adds qualitative insight into how that entanglement operates on the ground: competing role definitions of “fitness for purpose,” asymmetric workload incentives, uneven observability of quality defects, and cross–unit policy silos cause routine frontline adaptations to cascade into downstream integration and analytical fragility.

Consequently, seemingly straightforward technical interventions—such as EHR validation prompts, automated profiling rules, or monitoring dashboards—frequently stall or trigger workarounds when deployed without addressing the underlying workflow pressures and organizational boundaries that shape how data are created and reused. Meaningful, lasting progress requires moving beyond isolated technical upgrades toward coordinated socio–technical governance that aligns point–of–care workflow realities with downstream data standards, explicit multi–dimensional quality measurement, role–tailored training, and shared accountability across clinical, health information, and technical teams.

## Data Availability

The datasets generated and analyzed during the current study are not publicly available due to confidentiality and ethical restrictions. Interview transcripts contain identifiable information from healthcare professionals and cannot be shared. Key findings are fully reported within the manuscript.

## Acknowledgement

The author thanks all participating healthcare professionals for generously sharing their time and insights. Their contributions made this study possible.

## Declaration of Generative AI and AI–Assisted Technologies in the Writing Process

During the preparation of this work, the author used Microsoft Copilot, Google Gemini, and Grammarly for editing, polishing academic language, and improving clarity and organization of the manuscript. The author reviewed and edited the output as needed and takes full responsibility for the content of the published article.

## Ethics Approval

This study was approved by the Institutional Review Board of the University of the Cumberlands. All procedures involving human participants were conducted in accordance with the ethical standards of the institutional research committee and with the 1964 Declaration of Helsinki and its later amendments. All participants provided informed consent before data collection.

## Data Availability Statement

The datasets generated and analyzed during the current study are not publicly available due to confidentiality and ethical restrictions. Interview transcripts contain identifiable information from healthcare professionals and cannot be shared. Key findings are fully reported within this manuscript.

## Author Contributors

Phuong Pham conceptualized the study, conducted data collection, performed data analysis, and prepared the manuscript. The author reviewed and approved the final version of the manuscript.

